# CGB 2.0: an interactive framework for ultra-large mutation-annotated time trees

**DOI:** 10.64898/2026.12.29.26371662

**Authors:** Dalang Yu, Jianing Yang, Ruifang Cao, Bixia Tang, Jianwei Zhang, Xiao Yang, Junwei Zhu, Zhenwang Li, Jiaqi Wu, Takahiro Yonezawa, Rong Guo, Xuan Wang, Zhixin Wei, Zhonghui Weng, Ziqian Hao, Yunchao Ling, Wenming Zhao, Guoqing Zhang, Haipeng Li

## Abstract

The ongoing and divergent evolution of SARS-CoV-2 demands continuous and accessible genomic surveillance, which in turn depends on effective visualization of ultra-large mutation-annotated time trees. However, such visualization tools are still lacking. Here, we implemented a client-server framework and developed Coronavirus GenBrowser (CGB) 2.0. It supports visual interactive analytics for ultra-large mutation-annotated time trees, scaling up to tens of millions or even billions of nodes. CGB 2.0 decouples data storage from interactive rendering and generates visual-proxy trees by pre-determining the visible nodes of the original ultra-large tree. Because CGB server transfers only view-dependent data to clients, this approach not only ensures high-fidelity visualization but also reduces data transfer to only 0.20 KiB-1.24 MiB per request. CGB provides 120 practical analytical functions, including filtering, subtree extraction, mutation and Pango lineage searching, and lineage tracing, to meet different needs in epidemiological studies. CGB also provides eight freely accessible RESTful APIs and a network-independent mode for offline deployment, and can be integrated with public genomic databases. A web-based service is available at https://ngdc.cncb.ac.cn/cgb/. Overall, this framework has potential applications in pan-genomics and single-cell genomics beyond viral evolution, and even in rapidly accumulating non-biological datasets.

## Introduction

COVID-19, a respiratory infectious disease caused by SARS-CoV-2, has spread rapidly since its outbreak in late 2019^1,2^. Throughout the evolutionary history of SARS-CoV-2, its genetic diversity exhibited periodic increases and decreases during the pandemic phase and the subsequent endemic phase (Figure S1). We also observed that three deeply diverged Omicron sub-lineages are emerging (Figure S2). All these patterns revealed an ongoing and divergent evolution of the virus as it adapts in response to the shifting immune landscape in the human population. We also found that the causal mutations for the high viral transmissibility are recurrently emerged in Alpha, Delta, and Omicron variants of concern^3^, and SARS-CoV-2 is increasing its evolutionary space by expanding insertions^4^. Thus, the complex and dynamic evolutionary trajectories underscore the critical importance of sustained genomic surveillance to anticipate emerging threats.

Phylogenetic trees have been widely used as a tool to explore viral transmission and evolution^5–7^, and numerous phylogenetic trees containing millions to tens of millions of nodes have been constructed to explore SARS-CoV-2 evolution^8–10^. However, the unprecedented scale of these trees poses substantial challenges for conventional visualization tools, which lack adequate support for such data volumes. Several tools, such as Taxonium^11^ and an early version of the Coronavirus GenBrowser (CGB 1.0)^9^, are tailored for large-scale phylogenetic tree visualization. Taxonium specializes in visualization with limited search functionality for mutation-annotated trees, instead of mutation-annotated time trees. In contrast, CGB 1.0 facilitates the download, visualization, and analyses of phylogenetic trees. Its online version limited the analysis of up to approximately 20 thousand strains, whereas the standalone version supported up to one million strains. All these existing frameworks require loading entire datasets into local memory, which becomes a critical performance bottleneck as genomic data continue to expand. Therefore, there is an urgent need for a novel computational framework capable of supporting the analyses of phylogenetic trees at the ten-million or even billion strains scale.

To address this challenge, we developed a new version of the Coronavirus GenBrowser (CGB 2.0), which integrates a novel visual-proxy tree generation strategy. By leveraging a front-end/back-end architecture, CGB 2.0 enables efficient visualization of phylogenetic trees containing tens of millions of nodes. CGB 2.0 provides up to 120 functionalities (Supplementary Table 1) and supports interactive operations on ultra-large trees, allowing for comprehensive analyses on standard personal computers. CGB 2.0 can be installed locally by SARS-CoV-2 databases to query and visualize the evolutionary status of their own recorded strains. CGB 2.0 also implements eight Representational State Transfer (REST) APIs that are publicly and freely accessible. This has significant advantages in an era of rapidly expanding genomic data. Moreover, the framework is designed to be extensibility, enabling it to be adapted to various types of data beyond viral genomes, such as pan-genomics and single-cell genomics.

## Results

### Overviewing architecture of CGB 2.0

To overcome the scalability limitations of existing phylogenetic visualization tools, CGB 2.0 adopts a client-server architecture that decouples data storage and computation from interactive rendering (Fig. 1). The CGB server hosts a complete UFA-EpiTree, the mutation-annotated time tree, constructed using our framework for building million-genome-scale SARS-CoV-2 phylogenetic trees^4^. The server handles computationally intensive tasks such as filtering, search, and subtree extraction. Meanwhile, the client, running on the user’s local machine, is responsible for real-time visualization and user interactions. This architectural choice eliminates the need to load the entire tree into local memory, thereby removing the primary performance bottleneck that restricts existing tools.

**Fig. 1.**
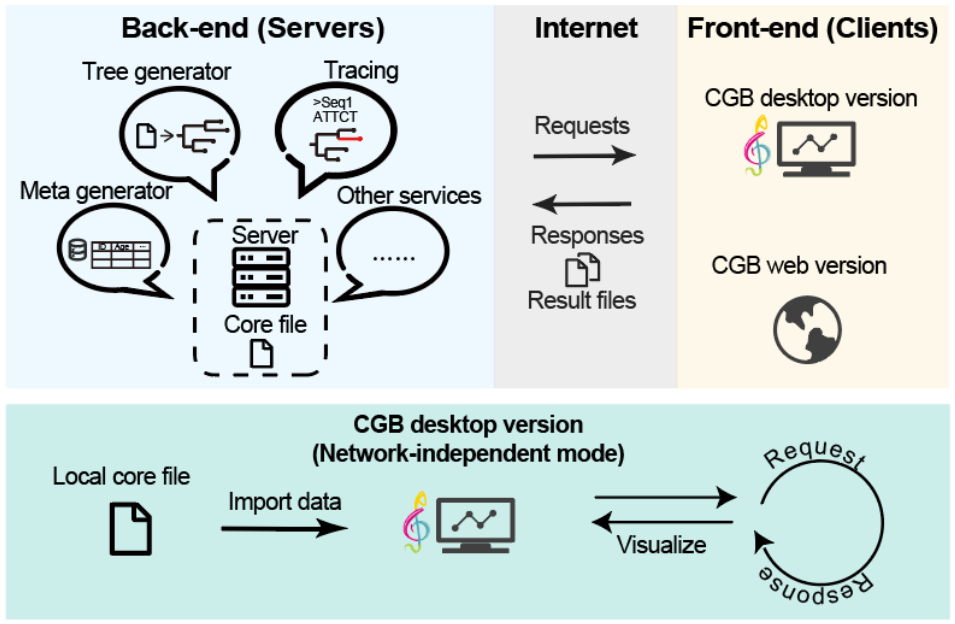
Architecture of CGB 2.0. The upper panel illustrates the client-server mode, in which remote servers function as the computational back-end, while either the CGB desktop application or a web browser serves as the front-end. The lower panel depicts the network-independent mode, where a single computer acts as both front-end and back-end.

The core files and back-end services of CGB 2.0 (Supplementary Table 2) are deployed on a server cluster (back-end), while both the web browser and the desktop version of CGB serve as clients (front-end). Under this architecture, the server delivers only the information required for the current view to client, enabling smooth navigation and interactive exploration of trees containing tens of millions of nodes on standard personal computers. Users can filter strains by collection date or geographic region, search for specific strains, collapse clades, and extract subtrees for detailed examination in real time.

Both stand-alone version and web version are provided. The web version is accessible at https://ngdc.cncb.ac.cn/cgb/ and https://www.biosino.org/cgb/ (Supplementary Fig. 3a). The stand-alone version (Supplementary Fig. 3b) is distributed as a plugin for eGPS (https://evolgenlab.github.io/egps/)^12^. The following sections describe how this is accomplished.

### Panoramic visualization of viral genome evolution at the billion-node scale

When visualizing an ultra-large UFA-EpiTree comprising millions or even billions of nodes, the nodes inevitably overlap, making most of them invisible. Therefore, it is sufficient to draw only the visible nodes to achieve high-fidelity visualization. The tree composed of these visible nodes is referred to as a visual-proxy UFA-EpiTree. We then developed an efficient method to generate visual-proxy trees in response to various user operations. Since the visual-proxy tree contains only a small subset of the original nodes, this strategy substantially reduces both data transmission and memory consumption. The strategy comprises four steps (Fig. 2a). First, the canvas is divided into sufficiently small grids. Second, each node in the original ultra-large tree is assigned a grid coordinate. Third, one representative node is selected for each occupied grid. Finally, these representative nodes are connected to generate the visual-proxy tree. The visual-proxy tree not only replicates the visual appearance of the ultra-large tree (Fig. 2b), but also incorporates annotations such as node IDs (CGB-IDs) and clade sizes, thereby supporting navigation and facilitating node localization within the ultra-large tree.

**Fig. 2.**
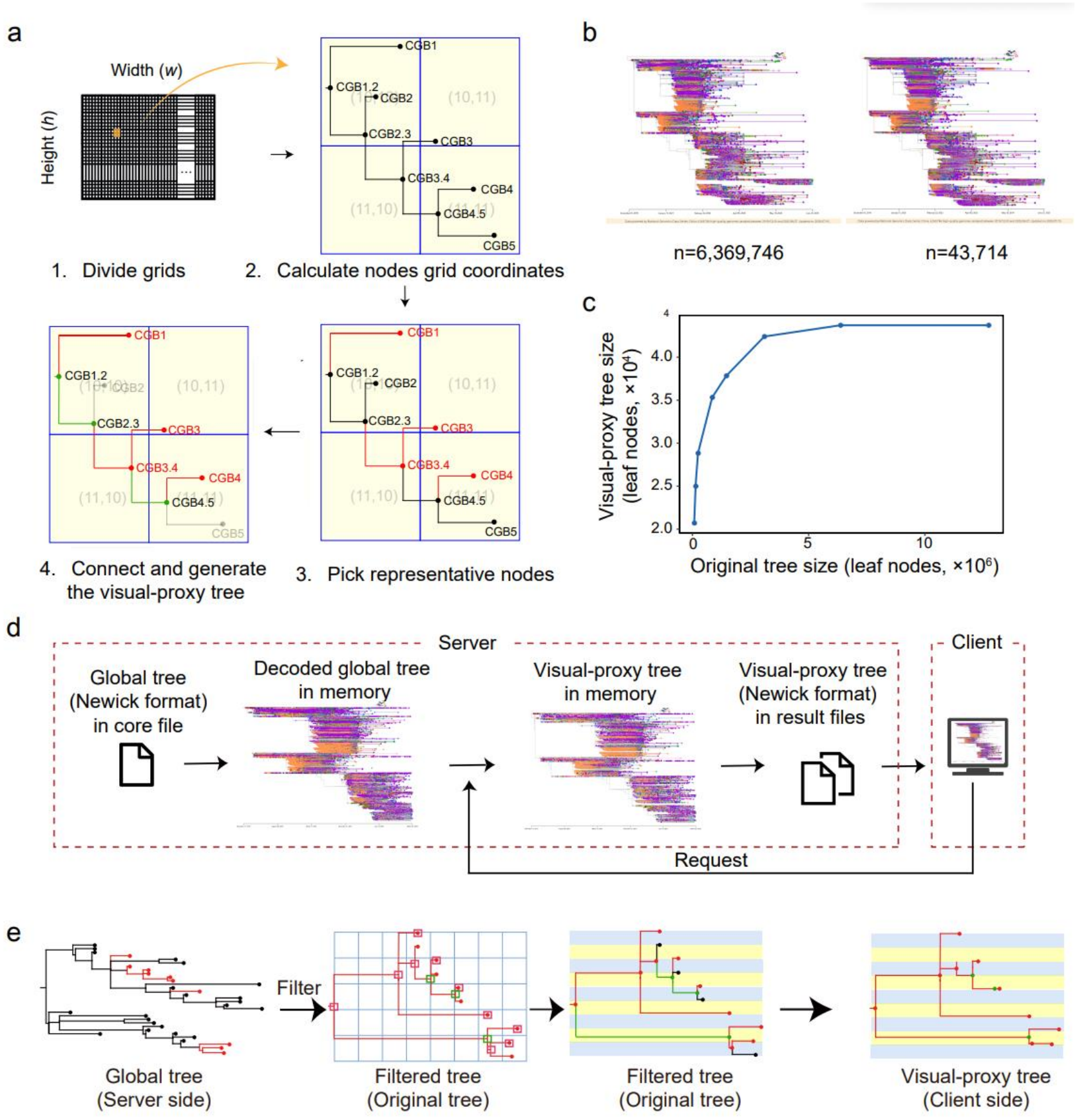
Visual-proxy tree generation. (a) Workflow for generating the visual-proxy tree. The canvas is divided into many small grids. Four magnified grids are shown, along with their associated five leaves and four internal nodes. Grid coordinates are displayed at the center of each grid. Representative nodes (highlighted in red) are identified for each grid, if any exist. Nodes (marked in green) are then selected to ensure tree connectivity. Unselected nodes are shown in gray and are discarded when generating the visual-proxy tree. (b) Visualization of a large-scale phylogenetic tree (left, *n* = 6,369,746 strains) and its visual-proxy tree (right, *n* = 43,714 strains). (c) Relationship between original tree size and visual-proxy tree size. (d) Workflow of the visual-proxy tree generation and data transmission. The global tree is decoded from a core file into memory. Upon a client request, a visual-proxy tree is generated on the server, encoded into result files, and transmitted to the client. The client then decodes and renders the tree for interactive visualization. (e) Schematic diagram of the visual-proxy tree generation process based on user operations. The global tree on the back end is first filtered according to user operations, with selected leaf nodes highlighted in red. In the resulting filtered original tree, representative nodes and additional connectivity nodes are marked with red and green boxes, respectively, and a grid is displayed. The last two sub-panels show how the visual-proxy tree is generated, against a background of yellow and blue bands. These bands are equally spaced, and their height is equal to *g*, the vertical gap length between two neighboring leaf nodes.

As the size of the original tree increased to about one million, the size of the corresponding visual-proxy tree first increased rapidly, then the growth rate slowed down, and it eventually reached a plateau at about 43,000 (Fig. 2c). Even for a tree with more than 10 million strains, the size of its visual-proxy UFA-EpiTree was only about 50,000, which was readily handled by ordinary computational hardware.

The workflow for generating visual-proxy trees is illustrated as follows (Fig. 2d). First, a back-end program running on the server parses a core file that contains a UFA-EpiTree or a mutation-annotated time tree along with its associated metadata, converts it into a tree data structure, and maintains it in memory. Upon receiving a client request, the program first determines whether the request matches a commonly used query. If so, the corresponding precomputed visual-proxy tree is retrieved and reused. Otherwise, a new visual-proxy tree is generated based on the user-specified parameters. The resulting visual-proxy tree is then encoded into a Newick-based format and streamed to the client for visualization. The data transfer per request is minimal (ranging from 0.20 KiB to 1.24 MiB), enabling fast transmission and smooth interactive visualization (Supplementary Table 3).

To accurately reconstruct the appearance of an ultra-large UFA-EpiTree from its visual-proxy tree, the coordinate of each proxy node needs to be precisely reproduced. First, the *x*-coordinates are computed using a conventional rendering algorithm, based on branch length information (in calendar days or mutations). Second, the *y*-coordinates are determined by allocating vertical intervals to each proxy clade according to the true clade size in the original tree, since the proportional sizes of clades in the visual-proxy tree differ from those in the original tree (Supplementary Fig. 4b). Similarly, the vertical interval between proxy leaf nodes is not constant and needs to be adjusted to account for unrepresented leaf nodes (Supplementary Fig. 4c). After the coordinates of each node are determined, the visualization needs to account for non-furcating nodes to faithfully recover the original branching structure using a virtual polyline rendering method (Supplementary Fig. 4d). Overall, CGB 2.0 enables the visualization of and interaction with ultra-large mutation-annotated time trees on ordinary personal computers, scaling up to tens of millions or even billions of nodes.

When a user operation occurs, both the preceding interaction history and current operation are jointly considered to generate the visual-proxy tree. CGB first sends the parameters of the user operation to the back-end server, which then filters the ultra-large global tree accordingly. The filtered tree is then used as input to produce a simplified yet visually consistent visual-proxy tree (Fig. 2e). This procedure is generally highly challenging due to the complexity of user operations. Technical details were provided in the Methods section.

CGB 2.0 supports three branch length display modes. The default mode displays branch lengths as calendar time, which is often used for inferring transmission dynamics and reconstructing the spread of SARS-CoV-2. The other two modes are genetic divergence (e.g., substitutions per site) and the number of mutations, both of which represent the degree of genetic difference among strains. Thus, the three modes meet different needs of users and the visual-proxy trees could be generated accordingly.

### 120 CGB analytical functions for navigating and analyzing UFA-EpiTrees

To facilitate the analysis of ultra-large UFA-EpiTrees, CGB 2.0 provides an advanced system that enables researchers to efficiently navigate and analyze the entire tree. The front-end/back-end architecture supports computationally intensive analytical functions, which have been implemented in both the stand-alone and installation-free web versions (Fig. 1). Researchers can search for clades of interest and extract critical strains for downstream analyses from among tens of millions or even billions of nodes. In total, CGB 2.0 provides more than 120 useful analytical functions (Supplementary Table 1), and several representative examples are summarized below.

Among these functions, search and filtering serve as core components. While preserving the search and filter capabilities available in CGB 1.0^9^, CGB 2.0 additionally supports Pango lineage^13,14^ search. Furthermore, CGB 2.0 introduces a parameter panel to facilitate the configuration of parameters applied to each subtree (Supplementary Fig. 5). This panel offers an alternative to mouse-based interactions for tree manipulation and simultaneously records all operations to ensure reproducibility. The specified parameters are also used to generate visual-proxy trees, enabling seamless communication between the back-end and the front-end.

To facilitate focused epidemiological investigation, CGB 2.0 includes flexible filtering options that allow users to subset strains by geographic region, collection time, or both. This feature enables researchers to examine local transmission dynamics, track temporal trends, and compare viral evolution across different spatiotemporal contexts directly within the interactive tree visualization. For example, a subtree of European strains collected during 2023 demonstrated how spatiotemporal filtering can be applied to reveal region-specific clustering and temporal patterns of viral spread (Fig. 3a).

**Fig. 3.**
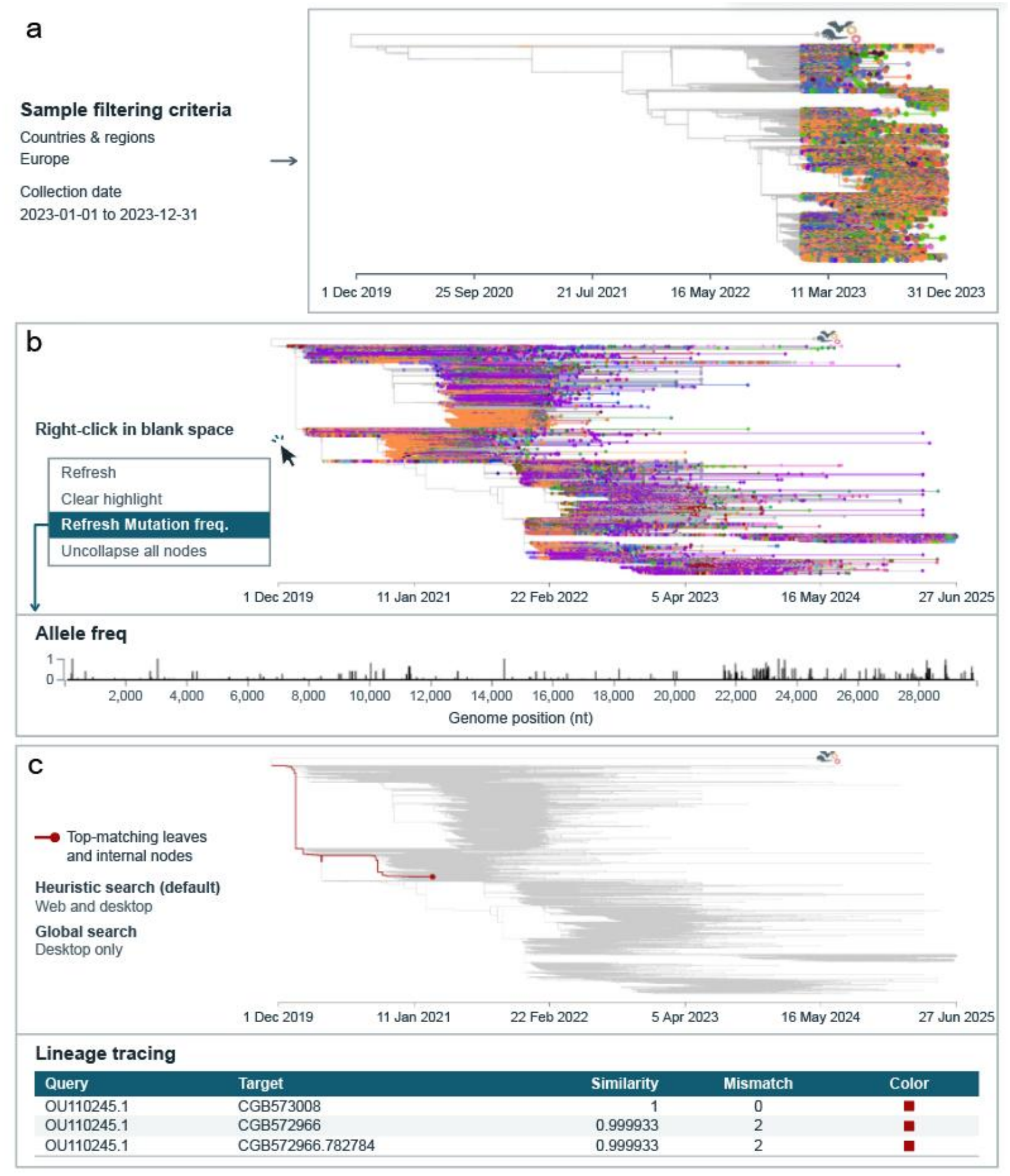
Representative analytical and visualization functions in CGB 2.0. (a) A filtered subset of strains collected in Europe in 2023. (b) Mutation frequency visualization function, showing genomic variation patterns across selected clades. (c) Lineage tracing function, supporting “Heuristic search” and “Global search” mode.

CGB 2.0 supports the calculation of mutation frequencies and enables lineage tracing (Supplementary Table 2). Through a pop-up menu (Fig. 3b), users can recalculate the mutation frequencies for the strains in the currently displayed tree. For each genomic position, the mutation frequency is calculated on the CGB servers, and the results are then transferred to the client and visualized in the allele frequency track.

CGB 2.0 also includes a lineage tracing function that identifies the top-matching leaves and internal nodes relative to the user-provided query sequences. Two tracing modes are provided (Fig. 3c). The default mode is heuristic search, which works on both the desktop and web versions and usually returns results in 13-44 seconds (Supplementary Table 3). Alternatively, the global-search mode is available only on the desktop version and evaluates all nodes in the entire tree, thereby ensuring optimal accuracy. This mode generally takes four to nine minutes to complete for a tree with 6,369,746 strains (Supplementary Table 3). Overall, this tracing tool enables users to rapidly determine the evolutionary placement of target strains within the ultra-large UFA-EpiTree.

Identical viral strains collected from different individuals carry important epidemiological information^6^ and reveal age-related transmission patterns^15^. In the UFA-EpiTree, there were 767,421 groups containing at least two strains with identical genomic sequences, involving approximately 3.5 million strains in total. Among these, 46,606 groups comprised at least ten strains with identical genomic sequences. The largest group contained 18,884 strains collected between September 2021 and May 2023 from 64 countries, with host ages ranging from 0 to 101 years. Because strains with identical genomic sequences shared identical properties in terms of virulence, antigenicity, immunogenicity, and immune evasion, they might serve as ideal subjects for studying variations in viral infectivity across different host populations. Thus, CGB implements a function, named the identical descendants finder, for investigating transmission patterns among strains that share identical genomic sequences. This function compares both leaves (collected strains) and internal nodes (ancestral strains), thereby offering the potential to explore the transmission dynamics of ancestral strains as well.

### CGB service performance and RESTful APIs

CGB 2.0 was built upon the Representational State Transfer (REST) architectural paradigm. All eight RESTful APIs are publicly and freely accessible (Supplementary Table 2), including the generation of visual-proxy trees and the acquisition of metadata. We evaluated the performance of those services (Supplementary Table 3). The generation of global visual-proxy trees usually responded within approximately one second. Since this is the most frequent request, global visual-proxy trees for common display resolutions have been cached on the CGB servers. Consequently, the response latency was mainly attributable to data transfer time over the internet. Although online data retrieval speed was influenced by network conditions, the small size of returned files ensured that internet bandwidth had only a limited impact on overall responsiveness. Other visual-proxy tree requests required varying processing times, generally ranging between 10 and 20 seconds. Information query services, such as retrieving strain metadata, responded immediately. Detailed documentation of the service architecture and RESTful API specifications was provided in our service manual.

Queuing under conditions of high user concurrency is also essential for maintaining system responsiveness. To address this, an object pool was implemented to improve performance during simultaneous multi-user access. Multiple instances of the global tree were pre-initialized and stored in the memory-resident object pool.

Upon receiving one request, one tree instance will be taken from the pool and used to generate a visual-proxy tree (Supplementary Fig. 6). The pool size is dynamically adjusted according to the load of CGB servers to sustain an optimal user experience. Furthermore, given that lineage tracing is computationally intensive, a dedicated object pool is allocated exclusively to this service. This isolation prevents resource contention and safeguards the responsiveness of other services.

To further improve the performance of CGB servers, we developed an optimized node storage method by compressing the metadata into two byte-arrays. This approach reduces memory usage. For a tree comprising 6,369,746 strains, it achieved a 38.7% reduction (1.9 GiB *vs* 3.1 GiB) compared to the in-memory storage structure used in CGB 1.0^9^. The new method lowers the computational overhead for large-scale tree visualization and accelerates local data import.

Based on this improvement, CGB 2.0 is able to provide a network-independent mode (Fig. 1a) designed to meet field or security requirements by enabling offline work. The required CGB data can be either pre-downloaded (https://ngdc.cncb.ac.cn/ncov/apis/) or generated locally by the UFA-EpiTree pipeline^4^. Users can then perform analyses by integrating their own data with the local CGB dataset. In this mode, the user’s computer functions as both the front-end and the back-end. After the entire dataset was pre-downloaded, the UFA-EpiTree was loaded and visualized within 28 seconds on a system with a 3.70 GHz CPU and 8 GiB of memory. Even on a laptop equipped with a 1.60 GHz CPU, the process completed in less than one minute (Supplementary Table 4).

### Integration with SARS-CoV-2 genome databases

SARS-CoV-2 genomes are usually released as individual records across multiple public databases^16–18^. The CGB provides a freely accessible link-based search feature that enables database users to trace the evolutionary status of a specific strain. Under the default setting, the strain is highlighted, while all other strains are shown in gray (Fig. 4). Since all accession numbers of CGB strains are publicly summarized and the CGB can be deployed locally, the CGB can be integrated into any databases to enable seamless querying and visualization of the strain’s evolutionary status. Examples of such integration can be found in the GenBase database (https://ngdc.cncb.ac.cn/genbase/)^19^.

**Fig. 4.**
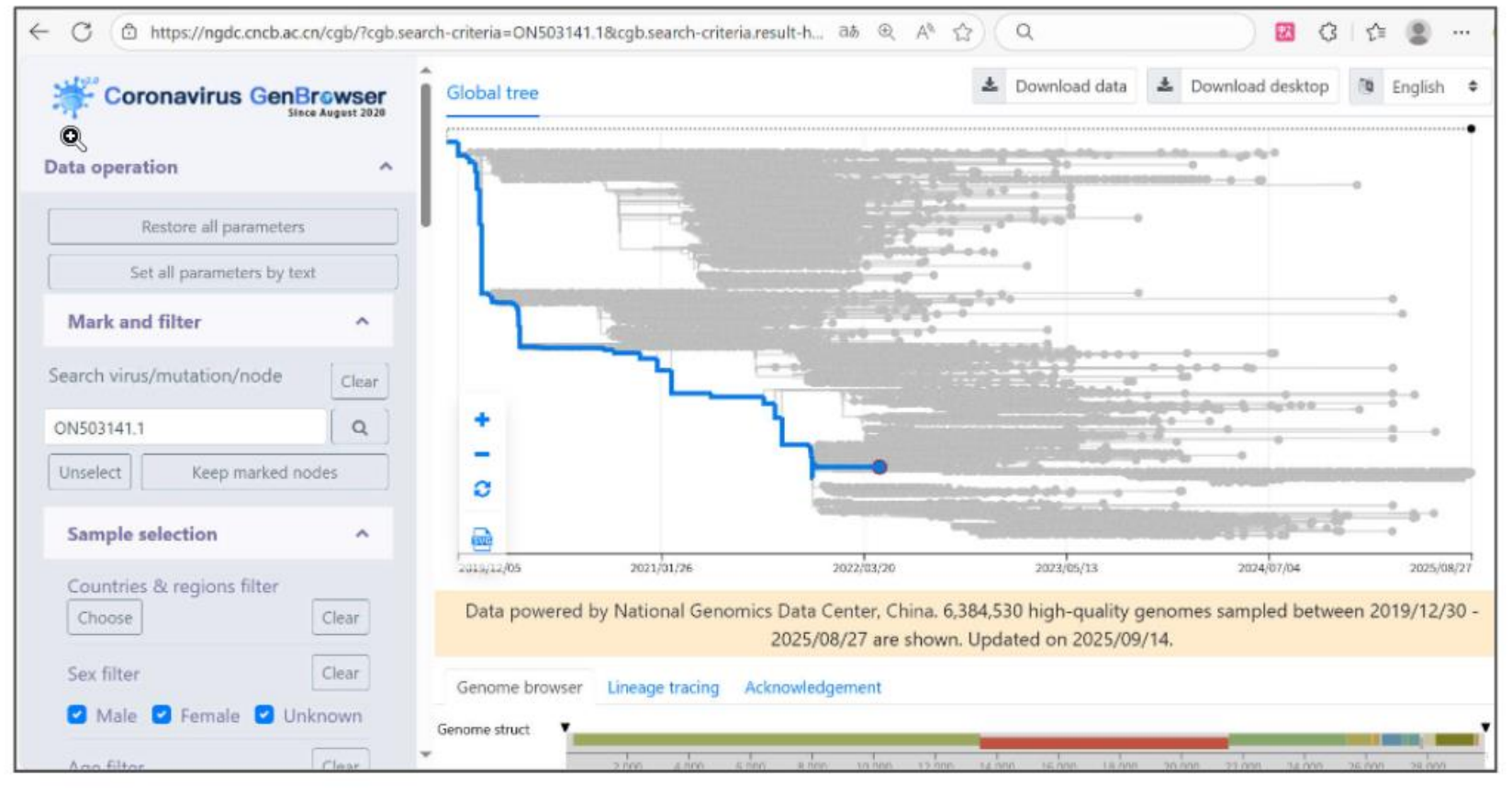
Linkage between CGB and SARS-CoV-2 databases. This illustrates the visualization resulting from using the CGB linking feature to integrate an external GenBank strain record (accession: ON503141.1). The link used for this example [is available here](https://ngdc.cncb.ac.cn/cgb/?cgb.search-criteria=ON503141.1&cgb.search-criteria.result-highlight=GRAY_OTHER&cgb.search-criteria.auto-select=YES).

## Discussion

The outbreak of SARS-CoV-2 created an unprecedented need for the visualization of mutation-annotated time trees, containing millions or even billions of nodes. Such a scale exceeded the capabilities of conventional tree visualization tools. As genomic data continue to accumulate, the associated computational demands and hardware requirements increase correspondingly. To address these challenges, we developed CGB 2.0. By generating visual-proxy trees and incorporating a front-end/back-end architecture, CGB 2.0 enables efficient visualization and interactive exploration of billion-node mutation-annotated time trees (UFA-EpiTree) on standard PCs. Each node is also associated with rich metadata, including collection country, host gender, host age, and other relevant epidemiological attributes. Such visualization is essential for exploring pathogen evolution and transmission, as both temporal and mutation information play crucial roles in epidemiological research.

The 120 useful analytical functions make CGB not only a visualization platform but also an integrated analytical environment, supporting online analyses such as strain filtering, lineage tracing, and interactive data exploration. It further incorporates user-centered design features, including an intuitive graphical interface, a scriptable parameter panel and a fluid visualization process, all of which collectively ensure an efficient and user-friendly analytical experience. Overall, the system is expected to significantly improve the accessibility and convenience of phylogenetic investigations.

Although the proposed framework relies on back-end computational resources, it also enables offline visualization and interactive analysis of large-scale mutation-annotated time trees on PCs. In addition, we have been maintaining and regularly updating a global mutation-annotated time tree built from high-quality SARS-CoV-2 strains since August 2020^4,9^. The associated data are publicly and freely accessible. Since the rectangular layout is well suited for analyzing and visualizing evolutionary relationships among viral strains and remains one of the most widely used representations for phylogenetic trees, CGB 2.0 currently adopts only this layout. Nevertheless, the framework described above is applicable to other layouts as well.

Although CGB 2.0 has been developed and applied in the context of SARS-CoV-2 strains, its underlying framework is readily extensible to other types of tree-structured data, including species trees, gene trees, and those derived from single-cell or population genomics. Thus, this work presents not merely a software tool but a scalable framework for visualizing and interactively exploring large-scale tree-based data structures. In the post-genomic era, this capability is essential since the exponential growth of biological datasets has created an urgent need for efficient processing and visualization of large-scale datasets. The same principle can even apply to non-biological domains. Therefore, as both biological and non-biological datasets continue to expand, the potential applications of this framework are expected to expand significantly.

## Materials and methods

### Data sources

An earlier dataset (version 2025-07-09) was used to evaluate the performance of CGB. The dataset comprised 6,369,746 SARS-CoV-2 strains isolated from human hosts.

### Compact tree storage with lower memory requirements

To optimize memory efficiency, a minimalistic data structure is implemented to store the mutation-annotated time tree (UFA-EpiTree) on back-end servers. The metadata is compressed into two byte-arrays: an information array that stores node attributes, and an index array that records the position of each attribute within the information array. All node attributes are categorized as either string or integer values, which are encoded as bytes. String-type attributes are encoded in American Standard Code for Information Interchange (ASCII), and integer values are converted to binary format to minimize memory requirements. The decimal type is also processed as a string and encoded using ASCII. Since the first attribute begins at index zero and requires no positional record, the index array starts from the second attribute’s position, marking the start positions of variable-length attributes such as mutations in the information array.

To demonstrate the advantage of this approach, we consider a simplified example involving only three attributes: node index, gender, and mutations. Consider a leaf node (node index 7) representing a viral strain that carried the mutation C3037T and was collected from a male host. In the core file, properties are separated by colons, such that the original node information for this example is recorded as “7:M:C3037T”. Under a conventional Java storage scheme, the node index (7) is an int, which requires 16 bytes. The gender (‘M’) stored as a char requires 16 bytes, and the mutation (“C3037T”) as a string, requiring a total of 88 bytes. In contrast, CGB 2.0 stores this information using two converted byte arrays: one information array [7, 77, 67, 51, 48, 51, 55, 84] and one index array [1, 2]. These values correspond to the ASCII codes: ‘M’ = 77, ‘C’ = 67, ‘3’ = 51, ‘0’ = 48, ‘7’ = 55, and ‘T’ = 84. In this case, the total memory required for the two arrays is only 48 bytes (24 bytes per array), achieving a memory reduction of approximately 45%. The memory usage above was measured using the standard Java RamUsageEstimator class. Overall, by adopting this dual-array structure, back-end servers can parse and store large-scale mutation-annotated time trees with high efficiency, owing to the substantial reduction in memory requirement.

### Grid division for visual-proxy tree generation

To generate the visual-proxy tree, the visualization canvas is first partitioned into rectangular grids based on screen dimensions and resolution parameters. To enable adjustable grid sizing, two parameters *x_dens_* and *y_dens_* are introduced to control the horizontal and vertical resolution, respectively. Both parameters range from 0 to 200, with a default value of 100. Then, *x_dens_*/100 is defined as the horizontal scaling factor and *y_dens_*/100 is defined as the vertical scaling factor. When *x_dens_* is set to 100, the scaling factor equals 1, resulting in no scaling. In this case, the number of horizontal grids corresponds exactly to the width value. When *x_dens_* is reduced to 10 (scaling factor = 0.1), the number of horizontal grids equals 0.1*w*, where *w* is the width of the visualization canvas, thereby reducing the number of nodes selected. Conversely, when *x_dens_* is increased to 200 (scaling factor = 2), the number of horizontal grids is doubled relative to *w*, consequently increasing the size of the visual-proxy tree. Supplementary Fig. 7 demonstrates how varying resolution parameters affect both the size and visual appearance of the resulting visual-proxy tree.

The units of width and height are not necessarily pixels, as the return values of the getWidth() and getHeight() functions in Java are adjusted according to the device’s DPI (dots per inch) settings. For display devices where physical dimensions correspond directly to pixel dimensions (e.g., a screen measuring 1000×800 pixels), the width unit corresponds exactly to pixels.

### Node coordinates of the original UFA-EpiTree

The classic tree rendering process consists of two steps: calculating node coordinates and rendering tree elements. In this section, we describe how to calculate the *x* and *y* coordinates of each node when rendering the ultra-large UFA-EpiTree using conventional rectangular layout.

The *x*-axis represents the calendar date by default, as the UFA-EpiTree is a mutation-annotated time tree. The *x*-coordinate of each node is determined by its branch length, which is proportional to the horizontal distance between the node and its parent. Branch length can be measured in units of (transmission) days, the number of mutations, or genetic divergence. The maximum cumulative branch length from the root to any leaf node is defined as the maximum horizontal extent. Together with the canvas width, this value determines a horizontal scaling ratio that enables accurate conversion of branch lengths into *x*-coordinates.

To calculate the *y*-coordinate of each node, the vertical gap length (*g*) between two adjacent leaf nodes in the original UFA-EpiTree is calculated first. In conventional rectangular layouts, leaf nodes are evenly spaced along the *y*-axis, resulting in uniform gap lengths across the entire tree (Supplementary Fig. 4a). The gap length is then calculated as *g* = ℎ/(*n* − 1) , where *h* is the canvas height excluding margins and *n* is the number of viral strains in the tree. Once the *y*-coordinates of all leaf nodes are established, the *y*-coordinate of each internal node is computed as the average of the *y*-coordinates of its direct children.

### Visual-proxy tree generation

To avoid unnecessary processing for small trees or subtrees, a reduction threshold is set. If the total number of viral strains does not exceed 20,000, all nodes are selected. This threshold is chosen because the corresponding core files can be readily transferred and the entire tree can be rendered directly.

When rendering an ultra-large number of nodes on a limited canvas, a large proportion of them becomes visually indistinguishable and therefore does not need to be rendered individually. Under such circumstances, it is sufficient to select only one representative node from each group of nodes that overlap within the same grid. Since the canvas is pre-partitioned into multiple grids (see the section above), the grid coordinate of each node can be subsequently determined. The grid coordinate indicates the grid in which the node is located. Then, one representative node is selected per grid for visual representation.

To efficiently select representative leaves and internal nodes, we implemented a two-dimensional boolean matrix to track grid occupancy across the canvas. Initially, all values are set to false, indicating that none of the grids are occupied. Each node is then assigned to a specific grid according to its coordinates and the grid boundaries (Fig. 2a). During tree traversal, a node is selected if it maps to an unoccupied grid. The corresponding matrix entry is then set to true. Nodes that map to an already occupied grid are excluded from selection.

After representative leaves and internal nodes are selected, a connection step is necessary since these nodes typically do not form a connected tree. For any internal node of the ultra-large UFA-EpiTree, if at least one of its descendants is selected, the node itself has to be retained. This ensures that all selected nodes form a fully connected tree. To accelerate computation, the connection step is fully integrated with the selection step, allowing the entire procedure to be completed in a single tree traversal. Finally, a compact visual-proxy tree is generated from the selected nodes of the original ultra-large UFA-EpiTree. The pseudo-code for the selection and connection steps is presented in Supplementary Algorithm 1.

### Visual-proxy tree generation under complex user operations

The visual-proxy tree generation process described above is only suitable for trees without user operations. This section describes the generation of visual-proxy trees when users perform various operations, including search, marking, and filtering. When user operations involve only search and marking, the generation of visual-proxy trees requires minimal modifications. An additional check is incorporated to determine whether a node satisfies the search and marking criteria. All nodes meeting these criteria are given priority when occupying grids. If multiple nodes within the same grid satisfy the search and marking conditions, only the first encountered node is selected.

For cases involving filtering operations, we developed an efficient process to avoid pre-generating a huge filtered tree. Rather than constructing a filtered tree, a flag is implemented to track nodes meeting the user filtering criteria. This flag defaults to false and is set to true for nodes that satisfy the filtering criteria. To maintain connectivity, the flags of all ancestral nodes of a flagged node are also set to true. If the number of flagged leaf nodes falls below the reduction threshold, all flagged nodes are included in the output. Otherwise, the coordinates of each flagged node are calculated, and representative leaves and internal nodes are selected from among those flagged nodes. Additionally, collapsed nodes must be retained. Overall, this boolean-based process avoids frequent node cloning and thus significantly reduces memory overhead.

The boolean-based process is then extended to accommodate more complex scenarios involving sequential filtering operations. A second flag is introduced for this purpose. Consider an initial filtered tree in which all nodes have been flagged. During subsequent filtering, nodes meeting the new criteria have their second flag set to true. CGB then transfers these second flag values to the first flag attributes and resets the second flag attribute to false. By alternating between these two boolean attributes, multiple iterative filtering operations are enabled without incurring the computational expense of tree cloning.

### Front-end coordinate calculation for visual recovery

The primary distinction between the conventional coordinate calculation and our visual recovery approach lies in the determination of vertical spacing. In conventional rendering, the vertical gap length (*g*) is determined solely by the number of leaf nodes and the canvas height excluding margins as described above. In contrast, the visual-proxy tree contains only a subset of nodes and leaves from the original ultra-large UFA-EpiTree. To faithfully recover the visual features of the original tree, the vertical space assigned to each displayed clade must reflect its original size rather than its reduced representation in the visual-proxy tree. Therefore, for each selected node, its original size (*m_i_*) is retained, defined as the number of descendant leaf nodes in the original UFA-EpiTree. The vertical range allocated to the *i*-th clade is then determined by its original size and calculated as (*V_i_* = *gm_i_*). In this way, large clades in the original tree retain proportionally larger vertical ranges after visual recovery, even when only a relatively small subset of their leaf nodes is preserved in the visual-proxy tree.

Because some leaf nodes were excluded during the construction of the visual-proxy tree, the gap length cannot remain equal to *g* that was calculated in the original tree. Instead, it must be dynamically adjusted according to the degree of leaf node reduction within each clade. Specifically, let *m_i_* denote the number of direct leaf descendants of the ancestral node of the *i*-th clade in the original tree, let *k_i_* denote the corresponding number in the visual-proxy tree. The adjusted gap length is calculated as *g_i_* = *gm_i_*/*k_i_*.

This adjustment redistributes the vertical space originally occupied by the excluded leaf nodes among the remaining selected leaf nodes. For example, as illustrated in Figure S4C, the basal clade contains five direct leaf descendants in the original tree and therefore occupies a vertical space of 5*g*. However, only two of these leaf nodes are retained in the visual-proxy tree. To preserve the original vertical range of this clade, the space corresponding to the three excluded leaf nodes is redistributed between the two retained leaf nodes, resulting in an adjusted gap length of *g_i_* = 5*g*/2 = 2.5*g* for each retained leaf node. Thus, the two retained leaf nodes collectively occupy the same vertical range that was originally assigned to the five leaf nodes, thereby allowing the recovered tree to preserve the relative vertical proportions of the original structure.

Additional adjustments are required when collapsed nodes are present. Before calculating the *y*-coordinates, the effective sizes of collapsed nodes and their ancestral nodes are updated. In our implementation, each collapsed node is assigned an effective size of 1, and the sizes of its ancestral nodes are then recalculated accordingly. This ensures that collapsed subtrees occupy a single visual position, thereby preserving the correct spatial relationships among the remaining branches.

### Visualization of non-furcating nodes in a visual-proxy tree

A non-furcating node is an internal node with a single direct child and can occur in visual-proxy trees and user-filtered trees. Only non-furcating nodes in visual-proxy trees require the following rendering treatment to reproduce the furcating pattern of the original UFA-EpiTree. In the conventional coordinate calculation, the *y*-coordinate of an internal node is determined by the average *y*-coordinates of its children. To accurately recover the furcating pattern, the following adjustment procedure is applied. For a non-furcating node, the *y*-coordinate of its first leaf descendant in the visual-proxy tree is used as the upper bound. Since the non-furcating node has only one child in the visual-proxy tree, the *y*-coordinate of the child is taken as the lower bound. The midpoint between the upper and lower bounds is then assigned as the adjusted *y*-coordinate of the non-furcating node. This adjustment enables polyline rendering at non-furcating nodes, thereby visually reproducing the original furcating patterns through connected segments.

### From Pango to CGB

The Pango nomenclature system is widely used for SARS-CoV-2 lineage designation^13,14^, while CGB has proposed a binary nomenclature system capable of assigning unique identifiers to internal nodes^9^. To establish a mapping between Pango lineages and CGB IDs, characteristic mutations defining each Pango lineage were extracted from the LAPIS^20^ open instance of CoV-Spectrum^21^. Mutations present in at least 75% of sequences within a lineage were defined as characteristic mutations. Data were downloaded afresh and updated quarterly. CGB clades containing all characteristic mutations of a Pango lineage were identified as candidate matches. When no exact match existed, up to 5% of the states were allowed to be missing. Because descendant lineages inherit characteristic mutations from their parental lineages, only the earliest candidate node and nodes occurring within a 60-day window of this initial node were retained. Candidates exhibiting 50% or more non-characteristic mutations were further filtered out. Based on the resulting Pango-to-CGB mapping, CGB enables direct querying of Pango lineages. Users can search for Pango lineages using the prefix “Pango=”, and variant of concern (VOC) names are also supported as query terms.

It is known that the Pango nomenclature system is by default based on a UShER tree while CGB IDs are assigned on a UFA-EpiTree. The UFA-EpiTree and the UShER tree exhibit a substantial degree of topological dissimilarity because insertions and deletions were ignored when constructing the UShER tree^22^. Therefore, a Pango lineage may not constitute a monophyletic cluster on the CGB platform.

## Supporting information

Service manual

## Data Availability

The data are available via https://ngdc.cncb.ac.cn/ncov/apis/ and archived at https://zenodo.org/records/25740633 (DOI: 10.5281/zenodo.25740633).

## Data and Code Availability

The data are available via https://ngdc.cncb.ac.cn/ncov/apis/ and archived at https://zenodo.org/records/25740633 (DOI: 10.5281/zenodo.25740633). All the source codes and the war package are available via https://github.com/EvolGenLab/CGB/tree/main/coronavirus.genome.browser2.0 and archived at https://zenodo.org/records/25743219 (DOI: 10.5281/zenodo.25743219). The desktop version is a plugin of the eGPS software, available on https://evolgenlab.github.io/egps/. After installing eGPS, click the Plug-ins menu and choose Coronavirus GenBrowser 2.0.

## Acknowledgments

This work was supported by the National Natural Science Foundation of China to J.Y. (no. 32600774), to D.Y. (no. 32400511), to Z.H. (no. 32300504), and to H.L. (no. 32630018), National Key R&D Program of China (to H.L., no. 2022YFF1203202), Shandong Province Higher Education Institution Youth Innovation and Technology Support Program (to Z.H., no. 2023KJ179), Taishan Scholar Young Expert Program of Shandong Province (to Z.H., no. tsqn202408254), the Eastern Talent Plan Leading Project (to H.L.).

## Contributions

D.Y., J.Y., R.C., B.T., J. Zhang, W.Z., G.Z. and H.L. conceived and designed the study. D.Y., J.Y. and J. Zhang designed the algorithm and data structures. D.Y., J.Y., J. Zhang and H.L. developed the standalone software. R.C., B.T., X.Y., J. Zhu, and W.Z. designed the web platform architecture and implemented the backend service and API. D.Y, J.Y., J. Zhang and Z.L. maintained the software. R.C. and B.T. kept the web platform running. J.W. and T.Y. translated the web interface into Japanese. R.G. and X.W. translated the web interface into French. Z. Wei translated the web interface into Hungarian. D.Y., J.Y. and J. Zhang drafted the manuscript. J.W., T.Y., Z. Weng, Z.H., Y.L., W.Z., G.Z. and H.L. reviewed and edited the manuscript. D.Y., J.Y., Z.H., W.Z., G.Z. and H.L. supervised the study and acquired funding. All authors read and approved the final manuscript.

