## Supplementary material for "CGB 2.0: an interactive framework for ultra-large mutation-annotated time trees": Service manual

### Service manual of CGB 2.0

This appendix provides a detailed description of the services available in CGB 2.0, including their functionalities, request methods, request parameters, and response formats.

**How to cite:**

Dalang Yu, Jianing Yang, Ruifang Cao, Bixia Tang, Jianwei Zhang, Xiao Yang, Junwei Zhu, Zhenwang Li, Jiaqi Wu, Takahiro Yonezawa, Rong Guo, Xuan Wang, Zhixin Wei, Zhonghui Weng, Ziqian Hao, Yunchao Ling, Wenming Zhao, Guoqing Zhang, Haipeng Li. (2027) CGB 2.0: an interactive framework for ultra-large mutation-annotated time trees. *medRxiv*, (to be submitted).

Jianing Yang, Jianwei Zhang, Junwei Zhu, Dalang Yu, Zhenwang Li, Bixia Tang, Yunchao Ling, Yining Yin, Ziqian Hao, Zhonghui Weng, Guoqing Zhang, Wenming Zhao, Haipeng Li. (2027) UFA-EpiTree: Ultra-fast, accurate construction and updating of total-variant genomic epidemiology trees. *medRxiv*, (to be submitted).

**More to read:**

Dalang Yu, Xiao Yang, Bixia Tang, Yi-Hsuan Pan, Jianing Yang, Guangya Duan, Junwei Zhu, Ziqian Hao, Hailong Mu, Long Dai, Wangjie Hu, Mochen Zhang, Ying Cui, Tong Jin, Cuiping Li, Lina Ma, Language translation team, Xiao Su, Guoqing Zhang, Wenming Zhao, Haipeng Li. (2022) Coronavirus GenBrowser for monitoring the transmission and evolution of SARS-CoV-2. *Briefings in Bioinformatics* 23:bbab583 (https://doi.org/10.1093/bib/bbab583)

### 1 Visual-proxy tree generation service

#### 1.1 Service description

This service is to generate a visual-proxy tree with a reduced sample size while preserving the visual fidelity of the original tree. It also supports advanced data analysis operations, such as strain search and filtering. Please note that this process is completely different from the generation of a subsample.

#### 1.2 Request method: POST

#### 1.3 Request URL: http://ngdc.cncb.ac.cn/cgbrest/tree/sample

#### 1.4 Request parameters

The service involves numerous parameters, which are categorized into "Basic parameters" and "User operation-related parameters".

##### 1.4.1 Basic parameters

| Parameter name | Description | Type | Example |
| --- | --- | --- | --- |
| width | Canvas width | int | 1000 |
| height | Canvas height | int | 800 |
| CGBID | To name each internal node or branch, the CGB binary nomenclature system was developed following the MRCA concept as follows. Each node of a viral strain is first assigned a permanent unique positive integer in the order of discovery. Assuming that an internal node has two sub-nodes that are named CGB1 and CGB2, this internal node is named CGB1.2. For an internal node with more than two sub-nodes, e.g., CGB7, CGB9, and CGB6, it is named with the two smallest CGB numbers, given the condition that the internal node is the MRCA of the two sub-nodes, separated by a dot; thus, this internal node is designated as CGB6.7. This naming process is very fast, and all nodes of the huge evolutionary tree can be named in seconds. | String | CGB1.3 |
| isZip | Specifies whether the returned stream is compressed in ZIP or XZ format | boolean | true |
| xDensity | The sampling algorithm divides the canvas into `width * height` grids and samples one node per grid for visualization. `xDensity/100` serves as the scaling factor for `width`. Minimum: 1, | int | 50 |

| | | | |
| --- | --- | --- | --- |
| | Maximum: 200, Default: 100. A value of 100 means no scaling (factor = 1). A value of 10 reduces the grid count to `width * 0.1`, while 200 increases it to `width * 2`. | | |
| yDensity | `yDensity/100` serves as the scaling factor for `height`. Minimum: 1, Maximum: 200, Default: 100. A value of 100 means no scaling (factor = 1). A value of 10 reduces the grid count to `height * 0.1`, while 200 increases it to `height * 2`. | int | 50 |

##### 1.4.2 User operation-related parameters

The visual-proxy tree generation service supports advanced operations such as strain search and filtering, so it is also necessary to record the user’s operations. This ensures that when the user performs the next operation, the existing operation records can be transmitted to the server simultaneously. Below are the parameters, categorized by functionality.

| Operation type | Parameter name | Parameter description | Type |
| --- | --- | --- | --- |
| Strain search | searchCriteria | This parameter is used to record search terms, supporting queries by strain names, accession numbers, mutations, or CGB IDs. Use semicolons (;) for OR, plus signs (+) for AND, double quotes (" ") for exact matches, and no quotes for fuzzy matches. Prefixes like `AccMut=` and `Pango=` enable cumulative mutation and lineage searches, respectively. A list is used to track sequential search conditions. | List<String> |
| Sex filter | hasDoneSexFilter | Indicates whether the sex filter is applied. Default: `false`. | boolean |
| | sexSelect | Specifies the selected sex(s): `M`, `F`, `U`, `MF`, `MU`, `FU`, or `MFU`. Effective when `hasDoneSexFilter` is `true`. | String |
| Date filter | hasDoneDateFilter | Indicates whether the date filter is applied. Default: `false`. | boolean |

| | | | |
|---|---|---|---|
| | dateStart | Start date for the date filter in `yyyy-MM-dd` format. Effective when `hasDoneDateFilter` is `true` . | String |
| | dateEnd | End date for the date filter in `yyyy-MM-dd` format. Effective when `hasDoneDateFilter` is `true`. | String |
| Age filter | hasDoneAgeFilter | Indicates whether the age filter is applied. Default: `false`. | boolean |
| | ageStart | Minimum age for the age filter. Effective when `hasDoneAgeFilter` is `true`. | int |
| | ageEnd | Maximum age for the age filter. Effective when `hasDoneAgeFilter` is `true`. | int |
| Countries & regions filter | hasDoneCountryFilter | Indicates whether countries & regions filter is applied. Default: `false`. | boolean |
| | countryCodes | List of the country codes of the selected countries or regions. Effective when `hasDoneCountryFilter` is `true`. | List<Integer> |
| Selected nodes filter | selfSelectedNodes | Records the CGB IDs of nodes manually selected by the user (e.g., via clicks). Excludes nodes selected via search. Format: numerical values with dots (e.g., ‘1.3’). | String[] |
| | descendantSelectedNode | Records the CGB ID of the selected node when the user needs to select the entire clade with the node as the root node. Format: numerical values with dots (e.g., ‘1.3’). Note that this array only records the nodes that the user needs to click and select additionally. Nodes selected by search terms do not need to be recorded in it. | String[] |
| | isSearchCriteriaFilte | Indicates whether search results of | List<Boolean |

| | | | |
|---|---|---|---|
| | red | a certain search term should be filtered. Each element corresponds to an entry in `searchCriteria`. | > |
| Node collapse | collapsedNodes | Records the CGB IDs of collapsed nodes. Format: numerical values with dots (e.g., ‘75056.84017’). | List<String> |
| Branch length display type | branchLegthType | Unit for branch lengths: ‘0’ (Time), ‘1’ (Mutation), or ‘2’ (Divergence). | int |

#### 1.5 Response Format

The service returns a ZIP archive containing two files: `mainDataFile.txt` and `returnedState.txt`.

##### 1.5.1 mainDataFile.txt

This file follows the CGB interface format, using a version with slight modifications to node definitions (version ‘v.in.2.0.0’). Key lines include:

Line 1: `#SARS-CoV-2 format eGPS v.in.2.0.0`

Line 2: `Updated on 625:1670101`

Note: This line indicates the data update time (days relative to December 1, 2019). ‘1670101’ is the total strain count (excluding outgroups).

Line 3: `Genome size 29903 | considered from 100 to 29800`

Note: This line specifies the SARS-CoV-2 reference genome length (29,903 bp) and the analyzed region (100–29,800).

Line 4: `Mutation rate per year per gene:`

Note: This information represents the estimated mutation rates for different genes, where the calculation incorporates various mutation types, including insertions and deletions.

Line 5: This line documents the phylogenetic tree’s topology and associated metadata. Compared to the CGB 1.0 format, the current version introduces some modifications, including the addition and removal of certain attributes. The refined format retains only the parameters essential for tree visualization and service requests, as detailed below:

(1) Internal nodes

`branchLength:size:numOfChildren:CGBID`

| Attribute | Type | Description |
|---|---|---|
| branchLength | double | Visualized branch length. The calculation varies by `branchLengthType`: |

| | | |
|---|---|---|
| | | • Time: Days relative to Dec 1, 2019 (0 = reference date; positive = after; negative = before; outgroups show as “:”)<br>• Mutation: Absolute mutation count<br>• Divergence: Mutation count / (29,800 – 100 + 1) |
| size | int | Total descendant count of this internal node. |
| numOfChildren | int | Child node count in the original tree. |
| CGBID | String | Node’s CGB ID without the `CGB` prefix (e.g., 1.3). |

(2) Leaf nodes

`nodeIndex:branchLength:countryCode`

| Attribute | Type | Description |
|---|---|---|
| nodeIndex | int | CGB ID without the `CGB` prefix. Outgroups use negative indices (e.g., -1). |
| branchLength | double | Same unit definitions as internal nodes. Empty (:) for outgroups. |
| countryCode | int | Telephone country code (Canada specially coded as 887). Omitted for outgroups. |

##### 1.5.2 returnedState.txt

The `returnedState.txt` file stores status notifications, the CGB IDs of nodes that need to be highlighted, and the value ranges for human host ages and strain collection dates. The file uses JSON format, with detailed specifications for each data field as follows:

| Information name | Type | Description |
|---|---|---|
| information | String | System status message.<br>• success: Operation completed successfully.<br>• error: Error occurred (followed by “:” and error details).<br>•warning: Warning message (e.g., “Results exceed 1000 records, only first 1000 returned”).<br>•message: System notification (e.g., server maintenance notice). |
| searchedNodes | List<String> | List of CGB IDs (e.g. “1.3”) for nodes that should be highlighted based on search criteria.<br>Note: Only includes nodes selected via search terms. Does not include nodes selected via other |

| | | |
| --- | --- | --- |
| | | operations (collapse, annotation, left-click select and ‘select all descendants’ button). |
| ageMin | int | Minimum age value of human hosts. |
| ageMax | int | Maximum age value of human hosts. |
| dateMin | int | Earliest collection date of all strains. |
| dateMax | int | Latest collection date of all strains. |

### 2 Lineage tracing service

#### 2.1 Service description

Finds the most similar nodes in the tree for user-uploaded sequences and returns the top matches based on the specified `numberOfRecord2keep`.

#### 2.2 Request method: POST

#### 2.3 Request URL: http://ngdc.cncb.ac.cn/cgbrest/tree/tracing

#### 2.4 Request parameters

| Parameter name | Description | Type |
| --- | --- | --- |
| All parameters of ‘Visual-proxy tree generation service’ | As above | As above |
| numberOfRecord2keep | Number of top matches to retain for per sequence. | int |
| ambiguousNucletideStrategy | `0`: Ambiguous bases (e.g., ‘N/G’) are not counted as mismatches.<br>`1`: Ambiguous bases (e.g., ‘N/G’) are treated as mismatches.<br>`2`: Excluded sites contain ambiguous bases from calculations. In this case, the length of the sequence included in the calculation may change. | int |
| tracingMode | `0`: Heuristic search.<br>`1`: Global search. | int |
| fastaFile | FASTA file containing query sequences. | File |

#### 2.5 Response format

(1) File record the visual-proxy tree (as in the “Visual-proxy tree generation service”).

(2) `tracing.json`: A JSON file recording tracing results with the following fields:

| Information name | Type | Example |
| --- | --- | --- |
| Query | String | hCoV19/Finland/THL202122821/2021 |
| Target | String | CGB1394934.1394987 |
| Similarity | double | 0.999764 |
| Mismatch | int | 2 |
| Differences | String | C100T, C21301T |

(3) `tracingState.json`: A JSON file recording information tips. Information can be `success`, `error`, `warning`, or `message`. If it is not `success`, a colon is added and the reason is explained.

### 3 Bulk leaf node information acquisition service

#### 3.1 Service description

Retrieves metadata for multiple leaf nodes in bulk.

#### 3.2 Request method: GET

#### 3.3 Request URL: http://ngdc.cncb.ac.cn/cgbrest/tree/leafExportInfo

#### 3.4 Request parameters

| Parameter name | Description | Type | Example |
| --- | --- | --- | --- |
| CGBID | Valid CG BID from the global tree. | String | `CGB1.3` or `1.3` |

#### 3.5 Response format

A TSV file with headers: `Leaf name`, `Accession number`, `CGB ID`, `Mutation`, `Collect date`, `Age`, `Sex`, `Country`, `Province`, `All mutations from root`.

### 4 Node mutation information acquisition service

#### 4.1 Service description

Retrieves mutation data for specified nodes.

#### 4.2 Request method: GET

#### 4.3 Request URL: http://ngdc.cncb.ac.cn/cgbrest/tree/nodeMutationInfo

#### 4.4 Request parameters

| Parameter name | Parameter description | Type | Example |
| --- | --- | --- | --- |
| CGBID | Valid CGB ID from the global tree. | String | CGB1.3 |

#### 4.5 Response format

A ZIP-compressed TSV file without headers. The first column is `CGBID` and the second column is `Mutation string`.

### 5 Node meta-data acquisition service

#### 5.1 Service description

Fetches supplementary metadata for nodes by CGBID.

#### 5.2 Request method: GET

#### 5.3 Request URL: http://ngdc.cncb.ac.cn/cgbrest/tree/nodeinfo

#### 5.4 Request parameters

| Parameter name | Description | Type |
| --- | --- | --- |
| CGBID | CGB ID of nodes that need metadata. The CGB ID must exist in the global tree. The service is not available for outgroups and their ancestors, as they do not have CGB IDs. | String |

#### 5.5 Response format

The response is formatted in JSON. The server retrieves the corresponding node information from the database based on the provided CGB ID. Note that tree-structural data (e.g., country information) is not included in this response. Additionally, the returned attributes differ slightly between internal nodes and leaf nodes.

##### 5.5.1 Internal nodes

| Attribute | Type | Example | Description |
| --- | --- | --- | --- |
| ntMut | List<String> | ["A1313T", "AAG12147-"] | Nucleotide mutations. May be empty. Use JSON format. |
| aaMut | Map<String, List<String>> | {"S":["D614G", "P681H"],"Orf1b":["E125K"]} | Amino acid mutations stored in a map. The key is the gene name and the value is the list of amino acid mutations for the gene. The value may be empty. Use JSON format. |
| inferedDate | int | 25 | Inferred date (days relative to December 1, 2019). Empty for root/outgroup nodes. |
| dateDownwardOffset | int | 0 or a positive value | Lower bound of the confidence interval (days earlier than `inferedDate`). Internal nodes only; leaves return 0. |
| dateUpwardOffset | int | 0 or a positive value | Upper bound of the confidence interval (days later than `inferedDate`). Internal nodes |

| | | | |
|---|---|---|---|
| | | | only; leaves return 0. |

##### 5.5.2 Leaf Nodes

| Attribute | Type | Example | Description |
|---|---|---|---|
| accessionNumber | String | MT039888 | Sequence accession number. Applies to leaf nodes only; Returns empty for internal nodes. Use JSON format with string values enclosed in double quotes. |
| StrainName | String | NanChang/JX216/2020 | Virus strain name (isolate). Applies to leaf nodes only; Returns null for internal nodes. Use JSON format with string values enclosed in double quotes. |
| ntMut | List<String> | ["A1313T","AAG12147-"] | Nucleotide mutations. This field may be empty. Use JSON format. |
| aaMut | Map<String, List<String> | {"S":["D614G","P681H"],"Orf1b":["E125K"]} | Amino acid mutations stored as a map. The key is the gene name and, the value is a list of amino acid mutations for the gene. The value may be empty. Use JSON format. |
| Gender | char | F | F (Female), M (Male), or empty if unavailable. Applies to leaf nodes only; empty for internal nodes. |
| Age | double | 45 or 0.5 | Age in years. This field may be empty. Applies to leaf nodes only; empty for internal nodes. |
| Province | String | Wuhan | Geographic region (parentheses are not allowed in names). Applies to leaf nodes only; empty for outgroups. Use JSON |

| | | | |
|---|---|---|---|
| | | | format. |
| date | int | 25 | Collection date (days relative to December 1, 2019). |

### 6 Genome mutation frequency acquisition service

#### 6.1 Service description

Calculates the mutation frequency for each genomic position in the current tree.

#### 6.2 Request method: GET

#### 6.3 Request URL: http://ngdc.cncb.ac.cn/cgbrest/tree/genomeMutFreq

#### 6.4 Request parameters

| Parameter name | Description | Type |
| --- | --- | --- |
| CGBID | CGB ID of the tree root in current tab | String |

#### 6.5 Response format

A tab-delimited string of containing 29,903 values (corresponding to the SARS-CoV-2 genome length). Each value represents the mutation frequency at the corresponding genomic position.

Example: `0.0 0.0 0.00082 0.00015 0.00005 0.00015 0.0 ...`

### 7 Identical descendants finder service

#### 7.1 Service description

Retrieves all identical descendants of a specific node.

#### 7.2 Request method: POST

#### 7.3 Request URL: http://ngdc.cncb.ac.cn/cgbrest/tree/coldchain

#### 7.4 Request parameters

| Parameter name | Description | Type |
| --- | --- | --- |
| All parameters of ‘Visual-proxy tree generation service’ | As above | As above |
| coldChainStartNode | CGB ID of the target node for which identical descendants are to be retrieved. | String |

#### 7.5 Response format

(1) File recording the visual-proxy tree (same as “Visual-proxy tree generation service”).

(2) `coldChain.json`: A JSON file recording the cold chain detection results, containing the following fields:

| Attribute | Type | Example |
| --- | --- | --- |
| CGBID | String | CGB1.3 |
| noMutatePathList | List<String> | ["CGB1.7", "CGB1.2"…] |

(3) `information.json`: A JSON file recording information tips via an information field. The value can be `success`, `error`, `warning`, or `message`. If the status is not `success`, a colon and the reason are appended to the value. The client should display a pop-up containing all returned information when a non-success value is parsed.

### 8 Pango lineages service

#### 8.1 Service description

Retrieves Pango lineage information for a given viral strain.

#### 8.2 Request method: GET

#### 8.3 Request URL: https://ngdc.cncb.ac.cn/ncov/api/es/genome/query

#### 8.4 Request parameters

| Parameter name | Description | Type |
| --- | --- | --- |
| q | The accession number of the target viral strain. | String |

#### 8.5 Response format

Returns a JSON object. The Pango lineage information is located at `result.data[].lineage`.

```
{
  "result": {
    "data": [
      {
        "lineage": "B.1.1.7"
      }
    ]
  }
}
```
