## Supplementary material for "CGB 2.0: an interactive framework for ultra-large mutation-annotated time trees"

*Corresponding authors: lihaipeng@sinh.ac.cn; gqzhang@sinh.ac.cn; zhaowm@big.ac.cn

33

Supplementary Algorithm 1: Visual-proxy tree generation

Description: Traverses a tree structure to select visual-proxy tree nodes, ensuring that parent nodes are selected whenever any child node is selected.

**Input**: Root node of the original tree

**Output**: Updates visualMatrix and node.sampledFlag throughout the tree

```
// Global variable: matrix to track occupied grid positions
BOOLEAN[][] visualMatrix

// Function: Traverse tree and update visualMatrix
FUNCTION traverse(Node node) RETURNS BOOLEAN
    DECLARE Node[] children = node.children
    DECLARE BOOLEAN isSelected = false
    DECLARE INTEGER xGridCoordinate, yGridCoordinate

    // Calculate node’s grid coordinates
    xGridCoordinate = calculateXCoordinate(node)
    yGridCoordinate = calculateYCoordinate(node)

    IF node.isLeaf() THEN
        // Leaf node handling
        IF NOT visualMatrix[yGridCoordinate][xGridCoordinate] THEN
            node.sampledFlag = true
            visualMatrix[yGridCoordinate][xGridCoordinate] = true
            isSelected = true
        END IF
    ELSE
        // Internal node handling
        DECLARE BOOLEAN needConnected = false

        // Recursively traverse all child nodes
        FOR EACH child IN children DO
            BOOLEAN childSelected = traverse(child)
```

```
            IF childSelected THEN
                needConnected = true
            END IF
        END FOR

        // Occupied the gird if the grid is not occupied before
        IF NOT visualMatrix[yGridCoordinate][xGridCoordinate] THEN
            visualMatrix[yGridCoordinate][xGridCoordinate] = true
            needConnected = true
        END IF

        // Mark current node if any child is selected or current position need to be occupied
        IF needConnected THEN
            isSelected = true
            node.sampledFlag = true
        END IF
    END IF

    RETURN isSelected
END FUNCTION
```

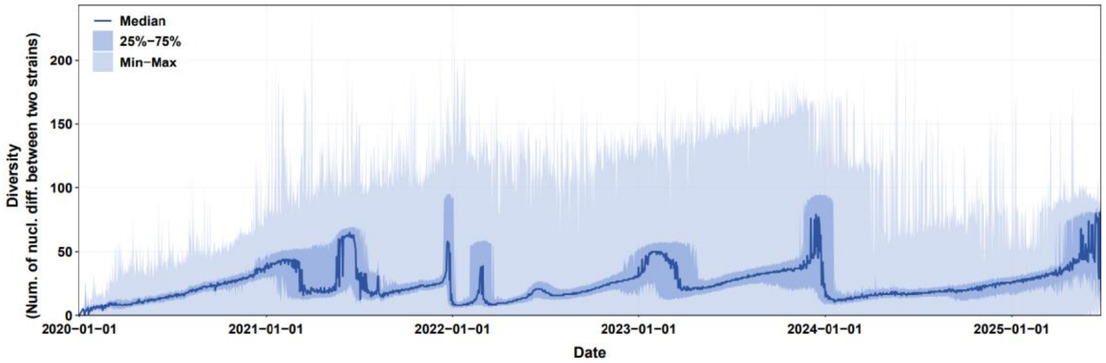


**Supplementary Figure 1. Temporal dynamics of viral strain diversity.**

Genetic diversity was measured by the number of nucleotide differences between two strains sampled on the same day. The dark blue line represents the median difference, the blue band indicates the interquartile range, and the light blue band illustrates the full range of observed differences.

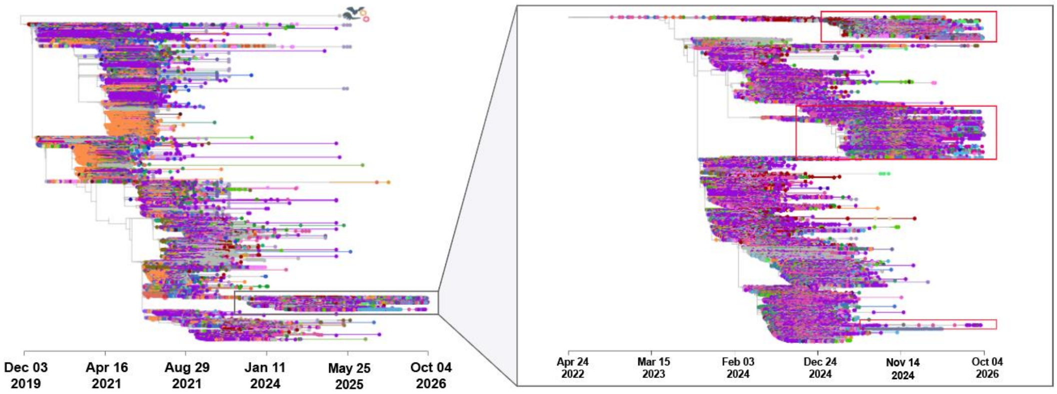


**Supplementary Figure 2. Ongoing and divergent evolution of SARS-CoV-2.**

The left panel shows the global phylogenetic tree of SARS-CoV-2 (version data. 2026-11-02). The three red boxes in the right panel highlight three circulating clades within the Omicron VOC, indicating that the virus is undergoing divergent evolution.

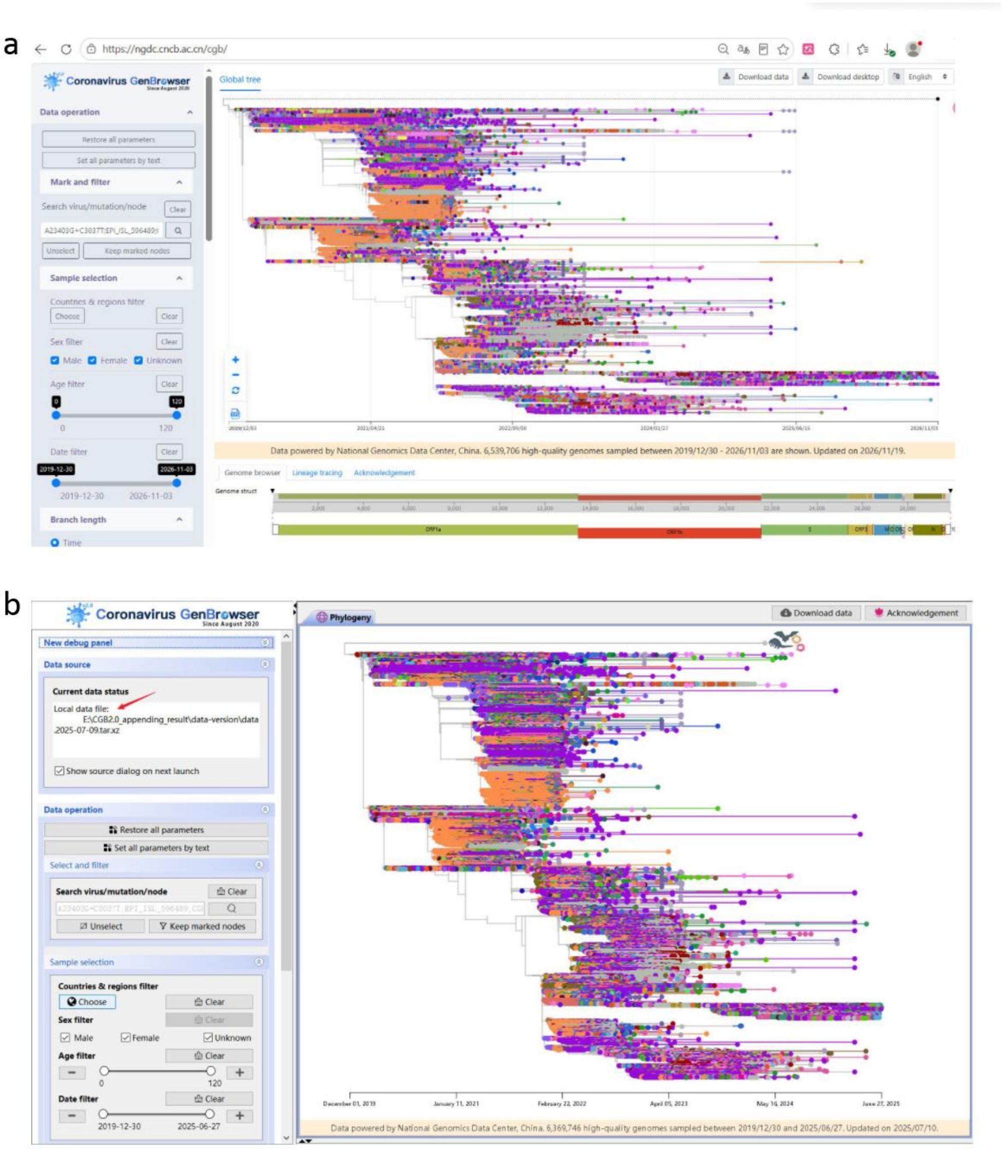


**Supplementary Figure 3. Visualization of CGB 2.0 on two client platforms.**

(a) Web version. The website is freely available at https://ngdc.cncb.ac.cn/cgb/ and https://www.biosino.org/cgb/.

(b) Desktop version. By default, the standalone application retrieves data from RESTful APIs. It also supports importing data locally. In this case, the application rendered the UFA-EpiTree loaded from local storage.

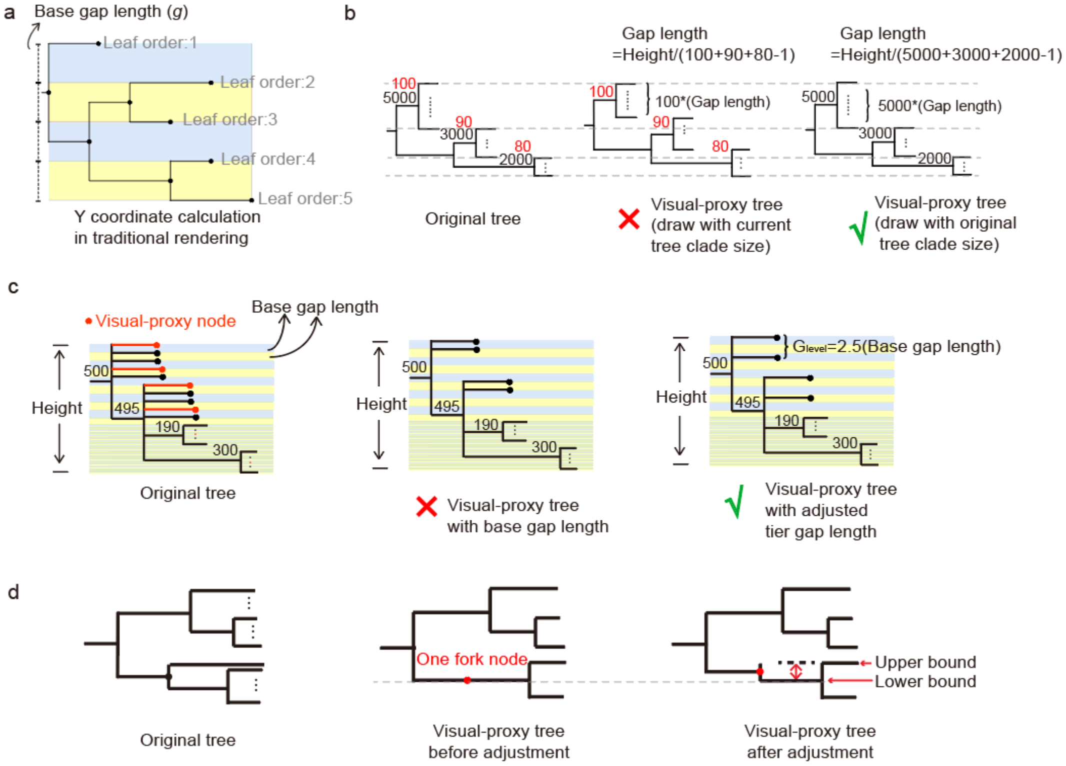


**Supplementary Figure 4. Schematic diagram of the visual recovery strategy on the client.**

(a) Y-coordinate calculation in conventional rectangular layout rendering. The yellow and blue bands equal the base gap length ($g$) between adjacent leaf nodes.

(b) Importance of considering the original tree clade size when drawing visual-proxy tree. The left panel shows the original tree. Black numbers indicate the original clade sizes (the number of descendant leaf nodes in the original tree), red numbers show the clade sizes of its visual-proxy tree. The middle panel displays the visual-proxy tree rendered using the clade sizes of the proxy tree (red numbers), resulting in distorted clade proportions. The right panel demonstrates the correct achievement of visual recovery using the original clade sizes (black numbers) for space allocation.

(c) Dynamic gap length adjustment. The left panel presents the original tree with the base gap length ($g$) represented by yellow and blue bands; the nodes selected for the visual-proxy tree are marked in red. The middle panel shows the visual-proxy tree where the y-coordinates of leaf nodes are computed using $g$. The right panel demonstrates improved preservation of clade proportions through tier-specific gap length adjustment.

(d) Rendering for non-furcating nodes in the visual-proxy tree. The left panel shows the original tree topology. The middle panel displays its visual-proxy tree without specialized rendering for non-furcating nodes, resulting in distorted branch geometry. The right panel illustrates the virtual polyline strategy, which accurately approximates the branching structure of the original tree.

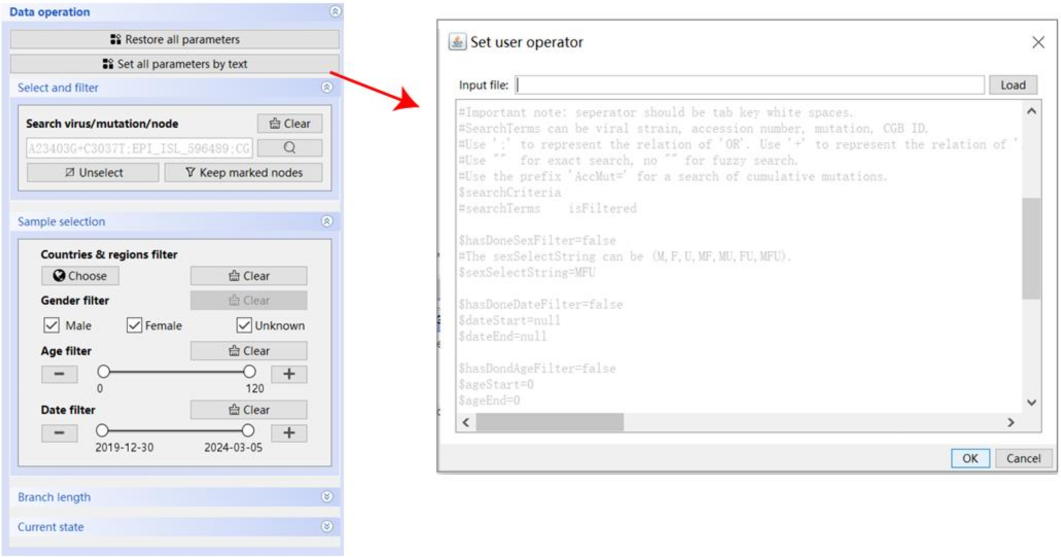


**Supplementary Figure 5. Parameter panel interface of CGB 2.0.**

The specialized parameter configuration interface of CGB 2.0 is accessible via the “Set all parameters by text” option.

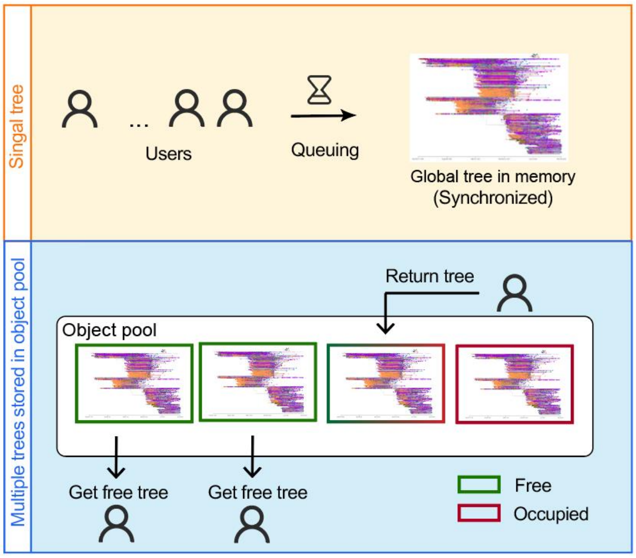


**Supplementary Figure 6. Advantage of the object pool in servers running CGB 2.0.**

The upper panel illustrates the single-tree scenario without an object pool. Only one global tree instance is maintained in memory. In this configuration, all incoming requests must be processed synchronously, potentially leading to queuing delays under concurrent access. The lower panel demonstrates the object pool implementation. Multiple tree instances are pre-initialized and maintained in an object pool, enabling each CGB server to process multiple requests concurrently. When a request arrives, the system checks for an available tree instance in the pool. If found, it is assigned to the request; otherwise, the request waits until one becomes available. Upon request completion, the tree instance is returned to the pool for reuse. In the schematic, green-bordered trees indicate available instances, red-bordered trees represent occupied instances, and the tree with both red and green borders depicts an instance that has just been returned to the pool and is transitioning back to the available state.

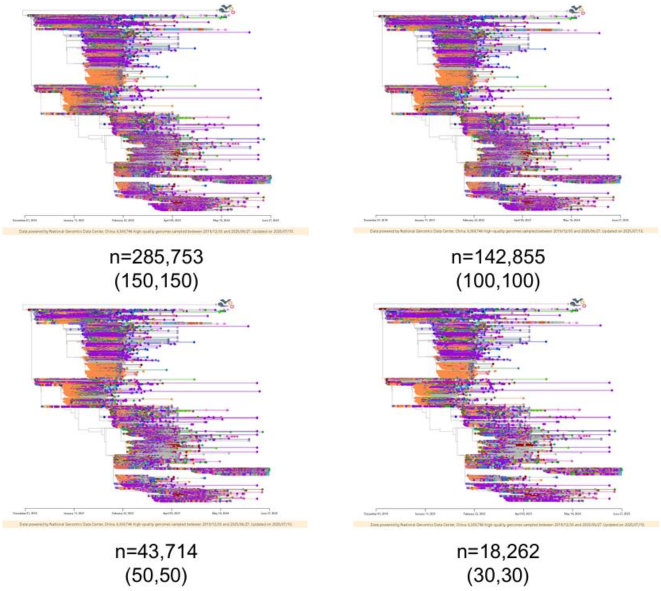


**Supplementary Figure 7. Visualization of the ultra-large mutation-annotated time tree (6,369,746 strains) with different density parameters.**

The canvas size is 1680 × 1050 pixels. The specific density parameter values and the resulting sample sizes (*n*) of the visual-proxy trees are shown below each image.

**Supplementary Table 1. 120 functionalities of CGB 2.0.**

| | Functionality | Stand-alone version | Web version |
| --- | --- | --- | --- |
| | **Data source** | | |
| 1 | Local data analysis | ● | ○ |
| 2 | Online data analysis | ● | ● |
| | **Search for strains/nodes** | | |
| 3 | Search for strains by viral strain name | ● | ● |
| 4 | Search for strains by accession number | ● | ● |
| 5 | Search for nodes by CGB ID | ● | ● |
| 6 | Search for nodes by mutations | ● | ● |
| 7 | Search for nodes by cumulative mutations | ● | ● |
| 8 | Search for nodes by Pango lineage | ● | ● |
| | **Strain selection** | | |
| 9 | Filter by marked status | ● | ● |
| 10 | Clear the marked status filter | ● | ● |
| 11 | Filter by countries & regions | ● | ● |
| 12 | Clear the countries & regions filter | ● | ● |
| 13 | Filter by gender | ● | ● |
| 14 | Clear the gender filter | ● | ● |
| 15 | Filter by age | ● | ● |
| 16 | Clear the age filter | ● | ● |
| 17 | Filter by collection date | ● | ● |
| 18 | Clear the date filter | ● | ● |
| 19 | Set parameters by text | ● | ● |
| 20 | Restore all parameters | ● | ● |
| 21 | Clear all markers in the nodes | ● | ● |
| | **Graphic effect settings** | | |
| 22 | Recolor certain nodes | ● | ● |
| 23 | Change font of leave and branch labels | ● | ○ |
| 24 | Change font of the data information | ● | ○ |
| 25 | Change font of $x$-axis and plotting scale | ● | ○ |
| 26 | Increase the line thickness of selected nodes | ● | ● |
| 27 | Decrease the line thickness of selected nodes | ● | ● |
| 28 | Increase the size of selected nodes | ● | ○ |
| 29 | Decrease the size of selected nodes | ● | ○ |
| | **Tree information settings** | | |
| 30 | Set whether to display the plotting scale for the phylogram | ● | ○ |
| 31 | Set whether to display leaf label | ● | ● |
| 32 | Set whether to show the data information | ● | ● |
| 33 | Set whether to show the $x$-axis | ● | ○ |
| | **Branch display settings** | | |
| 34 | Set divergence as branch length | ● | ● |

| | | | |
|---|---|---|---|
| 35 | Set number of mutations as branch length | ● | ● |
| 36 | Set time (days) as branch length | ● | ● |
| 37 | Display branch label in mutation string | ● | ○ |
| 38 | Display branch label in mutation bar | ● | ○ |
| 39 | Display branch label in branch length | ● | ○ |
| 40 | Highlight multiple-hit mutations in branch label | ● | ○ |
| **Color scheme settings** | | | |
| 41 | No color rendering | ● | ● |
| 42 | Rendering according to ‘countries & regions’ | ● | ● |
| 43 | Rendering according to continents | ● | ● |
| 44 | Rendering according to collection date | ● | ● |
| 45 | Customized rendering | ● | ● |
| **Tree layout settings** | | | |
| 46 | Adjust height scale by percentage | ● | ○ |
| 47 | Adjust width scale by percentage | ● | ○ |
| 48 | Lock aspect ratio | ● | ○ |
| 49 | Set whether to show root | ● | ● |
| 50 | Adjust root display length | ● | ● |
| 51 | Set the curvature of the branches | ○ | ● |
| **Context menu for leaf nodes**[†] | | | |
| 52 | Mark this node | ● | ● |
| 53 | Unmark this node | ○ | ● |
| 54 | Display more information | ● | ● |
| 55 | Recolor | ● | ● |
| 56 | Zoom in this node | ● | ○ |
| 57 | Swap nodes | ● | ○ |
| 58 | Present back mutations | ● | ○ |
| 59 | Display all mutations in Genomic Mutation Presenter module | ● | ○ |
| 60 | Display amino-acid mutations in Genomic Mutation Presenter module | ● | ○ |
| **Context menu for internal nodes**[‡] | | | |
| 61 | View this clade in new tab | ● | ● |
| 62 | View this clade (incl. hidden strains) in new tab | ● | ● |
| 63 | Mark this node | ● | ● |
| 64 | Unmark this node | ○ | ● |
| 65 | Select all descendant nodes | ● | ● |
| 66 | Set all descendant nodes unselected | ● | ● |
| 67 | Zoom in this node | ● | ○ |
| 68 | Display more information | ● | ● |
| 69 | Export leaves information | ● | ● |
| 70 | Swap nodes | ● | ○ |
| 71 | Ladderize up | ● | ● |

| | | | |
|---|---|---|---|
| 72 | Ladderize down | ● | ● |
| 73 | Collapse this node | ● | ● |
| 74 | Un-collapse this node | ● | ● |
| 75 | Annotations | ● | ● |
| 76 | Clear annotations | ● | ● |
| 77 | Recolor | ● | ● |
| 78 | Present back mutations | ● | ○ |
| 79 | Display all mutations in Genomic Mutation Presenter module | ● | ○ |
| 80 | Display amino-acid mutations in Genomic Mutation Presenter module | ● | ○ |
| | **Context menu for blank area of tree panel**[¶] | | |
| 81 | Refresh (Fit frame) | ● | ● |
| 82 | Recover all graphics effects | ● | ○ |
| 83 | Clear all annotations | ● | ● |
| 84 | Un-collapse all nodes | ● | ● |
| 85 | Cancel all selections | ● | ● |
| 86 | Select all descendants of marked nodes | ● | ● |
| 87 | Remove customized colors | ● | ○ |
| 88 | Export figure | ● | ○ |
| 89 | Refresh mutation frequency | ● | ● |
| | **Other mouse actions** | | |
| 90 | Zoom in/out by mouse scrolling | ● | ● |
| 91 | Tooltip for viewing tree node information | ● | ● |
| 92 | Node selection by mouse left clicks | ● | ○ |
| | **Genome browser** | | |
| 93 | Genome structure track | ● | ● |
| 94 | Key domains track | ● | ● |
| 95 | Allele frequency track | ● | ● |
| 96 | Similarity plot track | ● | ● |
| 97 | Rendering settings for similarity plot | ● | ● |
| 98 | Parameter settings for similarity plot calculation window | ● | ● |
| 99 | Nucleotide alignment track | ● | ● |
| 100 | Amino acid alignment track | ● | ● |
| 101 | Primer sets track | ● | ● |
| 102 | Customized “primer sets” track | ● | ○ |
| 103 | Customized “key domains” track | ● | ○ |
| 104 | Show/hide certain track | ● | ○ |
| 105 | Genomic region start/end position setting | ● | ● |
| 106 | Adjust displayed genomic region by mouse drugging | ● | ● |
| | **Analysis** | | |

| | | | |
|---|---|---|---|
| 107 | Identical descendants finder | ● | ● |
| 108 | Lineage tracing (Ignore ambiguities, Heuristic search mode) | ● | ● |
| 109 | Lineage tracing (Ignore ambiguities, Global search mode) | ● | ○ |
| 110 | Lineage tracing (Ambiguous nucleotides as different nucleotides, Heuristic search mode) | ● | ● |
| 111 | Lineage tracing (Ambiguous nucleotides as different nucleotides, Global search mode) | ● | ○ |
| 112 | Lineage tracing (Exclude ambiguities, Heuristic search mode) | ● | ● |
| 113 | Lineage tracing (Exclude ambiguities, Global search mode) | ● | ○ |
| 114 | Highlight all tracing records | ● | ● |
| 115 | Highlight single tracing record | ● | ● |
| 116 | Clear all tracing graphic effects | ● | ● |
| 117 | Clear graphic effects of single tracing record | ● | ● |
| 118 | Change the render color of tracing records | ● | ● |
| 119 | Export tracing results | ● | ● |
| | **Integration with SARS-CoV-2 genome Databases** | | |
| 120 | Example: https://ngdc.cncb.ac.cn/cgb/?cgb.search-criteria=C_AA082168.1&cgb.search-criteria.result-highlight=GRAY_OTHER&cgb.search-criteria.auto-select=YES | ○ | ● |

† The right-click menu is available on each leaf node.

‡ The right-click menu is available on each internal node.

¶ The right-click menu is available on the blank area of the tree panel.

**Supplementary Table 2. RESTful APIs provided by CGB 2.0.**

| Service | Function |
| --- | --- |
| Visual-proxy tree generation service | Supports any client operations that require tree updates. |
| Bulk leaf nodes information acquisition service | Retrieves information for multiple leaf nodes at once for leaf label display or data export. |
| Nodes mutation information acquisition service | Retrieves mutation information for nodes within a subtree for further applications (e.g., branch label display). |
| Node meta data acquisition service | Retrieves metadata for a given node for further applications (e.g., the node tooltip display). |
| Lineage tracing service | Provides lineage tracing functionality based on the current tree. |
| Genome mutation frequency acquisition service | Retrieves the mutation frequency of each genomic position for a specific clade of the global tree and displays in the allele frequency track. |
| Identical descendants finder service | Retrieves all identical descendants of a given node. |
| Pango lineages service | Obtains Pango lineage of a viral strain. |

**Supplementary Table 3. RESTful API performance.**

| Service | Operation | Response time (s) | Returned data size (KiB) |
|---|---|---|---|
| Visual-proxy tree generation service | Get global tree. | 0.57-1.39 | 1244.80 |
| | Search single node | 11.43-13.80 | 910.71-910.92 |
| | Filter the tree to keep single node | 11.34-16.22 | 0.67-1.79 |
| | Search nodes with certain mutation | 10.10-17.25 | 910.71-922.97 |
| | Filter the tree to keep nodes with certain mutation | 16.07-18.95 | 0.27-32.61 |
| Bulk leaf nodes information acquisition service | Get leaf nodes information for a certain clade (n<1000) | 0.57-2.78 | 0.40-62.74 |
| Nodes mutation information acquisition service | Get nodes mutation information of a certain clade (n<1000) | 0.70-2.14 | 0.20-14.65 |
| Node meta data acquisition service | Get meta data of a certain node | 0.12-1.64 | 0.17-0.29 |
| Lineage tracing service | Trace certain strains use global search | 246.15-500.44 | 386.76-387.27 |
| | Trace certain strains use heuristic search | 12.53-43.72 | 386.76-387.27 |
| Genome mutation frequency acquisition service | Calculate mutation frequency for global tree | 8.52-10.68 | 34.02 |
| Identical descendants finder service | Find identical descendants for a certain node | 6.97-12.49 | 386.61-387.13 |
| Pango lineages service | Obtain Pango lineage of a viral strain | 0.07-2.31 | 1.10-1.83 |

#The data deployed on the server during the performance test is “data.2025-07-09”, which contains 6,369,746 strains. The “Response time (s)” and “Returned data size (KiB)” columns show the response time range and returned data size range for fifty individual requests.

**Supplementary Table 4. Performance of CGB 2.0 (Stand-alone version) on local data during data import.** [#]

| Memory | CPU | Time (seconds) |
| --- | --- | --- |
| 8GiB | Intel Xeon E5-1660 v2 @ 3.70GHz | 28 |
| 16 GiB | Intel Xeon E5-1660 v2 @ 3.70GHz | 27 |
| 8 GiB[*] | Intel Core i5-8250U @ 1.60GHz | 57 |

### The data used is version “data.2025-07-09”, a tree built with 6,369,746 SARS-CoV-2 strains

* This computer is a laptop.
